# Divergent effects of genetic risk for type 2 diabetes and BMI among individuals taking clozapine for treatment refractory schizophrenia

**DOI:** 10.64898/2026.12.14.26370485

**Authors:** Anthony B Mutema, Dan J Siskind, Jessica M Adsett, Richard K Parker, Penelope A Lind, Sarah E Medland

## Abstract

Clozapine is the treatment of choice in treatment resistant schizophrenia (TRS), but it is associated with a high burden of metabolic adverse drug reactions (ADRs). Evidence from recent studies suggests that metabolic abnormalities may predate long-term antipsychotic treatment exposure. Using data from 672 ClozaGene study participants, we examined whether polygenic risk scores (PRS) for type 2 diabetes (T2D) and body mass index (BMI) were significantly higher among those who self-reported clozapine-associated T2D and weight gain compared to those who did not. In multivariable regression analyses adjusted for age, sex, BMI, clozapine dose, smoking status, metformin use, and the first 4 ancestry principal component scores, we show that while the PRS for T2D in the general population was a significant independent predictor of clozapine-associated T2D (OR=1.69, 95% CI 1.20–2.42, *p*=0.003), the PRS for BMI did not predict clozapine-associated weight gain (OR=1.12, 95% CI 0.90–1.40, *p*=0.304). Importantly, metformin use was independently associated with substantially lower rates of both clozapine-associated weight gain (OR=0.35, 95% CI 0.21–0.58, *p*<0.001) and T2D (OR=0.08, 95% CI 0.04–0.14, *p*<0.001), whereas clozapine dose was not associated with either outcome. These findings suggest that incorporating genetic risk profiling for T2D, alongside prophylactic metformin treatment may further reduce the burden of metabolic ADRs associated with clozapine treatment.

## Introduction

Clozapine, the treatment of choice in TRS carries a high risk of metabolic adverse drug reactions (ADRs)^1,2^ and patients treated with clozapine consistently rank poorly on all measured cardiometabolic parameters^3–5^. Previous research has linked clozapine exposure to weight gain, central obesity, dyslipidaemia, insulin resistance, and type 2 diabetes (T2D)^6–8^ but the mechanisms underlying these ADRs have remained incompletely understood.

Multiple mechanisms have been implicated in clozapine-associated metabolic dysfunction, including the suppression of insulin^8^ and glucagon-like peptide-1 (GLP-1) secretion^9^, hyperphagia^10,11^, reduced energy expenditure^11^, inflammatory signalling, and mitochondrial dysfunction in insulin responsive cells^12^. One proposed mechanism involves antagonism of acetylcholine muscarinic receptors on pancreatic beta cells^8^, and intestinal L-cells^9^ leading to reduced insulin and GLP-1 availability, thereby impairing glucose homeostasis and increasing susceptibility to T2D. Furthermore, in vitro studies suggest that clozapine exposure induces an inflammatory response and mitochondrial dysfunction in insulin responsive cells, exacerbating metabolic dysfunction^12^. More recently, inhibition of melanocortin 4 receptors (MC4R) signalling within the paraventricular nucleus of the hypothalamus has been proposed as the central mechanism underlying clozapine-associated ADRs, including hyperphagia, increased adiposity, and impaired glucose homeostasis^10^.

Clozapine-associated weight gain and obesity have been linked to alterations in eating patterns and reduced energy expenditure leading to fat accumulation. These effects are thought to arise, at least in part, through antagonism of GLP-1 and hypothalamic histamine H1 receptors^9,11^. Additional pathways involving serotonergic and adrenergic receptors signalling likely contribute to the metabolic dysregulation associated with clozapine treatment.

Clinical trials in psychiatric populations have robustly demonstrated the efficacy of both metformin and GLP-1 receptor agonists (GLP-1RAs) against clozapine-associated metabolic ADRs^13,14^. Consequently, current treatment guidelines recommend metformin co-prescribing^13,15^, alongside regular monitoring of weight, glycaemic control (HbA1c), and lipids^16^.

There is emerging evidence that metabolic abnormalities may predate long-term antipsychotic treatment^17^. Genetic studies have identified substantial overlap between schizophrenia (SCZ) and metabolic syndrome, suggesting a shared genetic architecture^18,19^ that may involve inflammatory, neuroendocrine, and behavioural pathways^19,20,21^. Although a bidirectional causal relationship between SCZ and T2D has been postulated, current evidence remains inconclusive^22^. Consequently, it remains unclear whether the metabolic dysfunction observed in patients with TRS reflects SCZ-related pathophysiology, shared genetic susceptibility to SCZ and cardiometabolic disease, or the effects of clozapine.

Genome-wide association studies (GWAS) have reported the SNP-based heritability of T2D and body mass index (BMI) to be 6.4-11.2%^23^, and 22.4%^24^, respectively, with both traits influenced by thousands of common genetic variants of modest effect^24,25^. Although GWAS have not yielded genome-wide significant loci for antipsychotic-induced weight gain or T2D, molecular pathway analysis reveals significant enrichment of genes relevant to obesity^26^ and recent studies have identified candidate markers for clozapine-associated metabolic dysfunction^27^. These findings support the hypothesis that genetic pre-disposition may increase the risk of developing T2D and excessive weight gain in clozapine-treated patients.

Polygenic risk scores (PRS) aggregate the effects of common genetic variants into a singular quantitative measure reflecting inherited susceptibility to disease^28^. By capturing an individual’s estimate of inherited risk, PRS provide a powerful framework for estimating the contribution of genetic liability to clinical outcomes. The predictive utility of PRS for metabolic traits in the general population has been robustly demonstrated^25,29^, underscoring their potential utility in precision psychiatry and supporting their integration in predictive algorithms for treatment planning^28^.

We hypothesized that metabolic traits in the general population and clozapine-associated metabolic ADRs have shared genetic aetiology, with clozapine acting as the environmental exposure that unmasks underlying genetic risk. To investigate this relationship, we leveraged publicly available GWAS summary statistics to calculate PRSs for BMI (PRS*_BMI_*) and T2D (PRS*_T2D_*) and evaluated their incremental predictive value in multivariable models combining genetic liability with clinical and demographic factors for predicting self-reported clozapine-associated T2D and weight gain.

## Results

### Characteristics of study participants

Genotype and phenotype data were available for 762 ClozaGene participants, of whom 41.6% were female. The mean (SD) age of participants at time of the survey was 46 (10.7) years (range 18–66 years), with no evidence of a significant age difference between males and females (t=0.82, 95% CI-0.91 –2.20, *p*=0.42). Among the 707 participants for whom BMI data were available (Table 1, Supplementary Figure 1), the mean (SD) BMI was 30.9 (7). A Wilcoxon rank-sum test indicated that BMI was significantly higher among female (32.4) than male (29.9) participants (W=47954, *p*<0.001).

**Table 1:** Distribution of participant clinical characteristics by sex and ancestry.

| Characteristic | All ancestries (N=762) |  |  | European ancestry (N=672) |  |  |
|  | Male | Female | Total | Male | Female | Total |
|---|---|---|---|---|---|---|
| Participants, *n (%)* | 445 (58.4) | 317 (41.6) | 762 (100) | 400 (59.5) | 272 (40.5) | 672 (100) |
| Participant age in years, Mean (*SD*) | 46.3(10.6) | 45.6(10.9) | 46 (10.7) | 46.3 (10.6) | 46.4 (10.9) | 46.4 (10.7) |
| Body mass index in kg/m<sup>2</sup>, Mean (*SD*) | 29.9 (5.8) | 32.4(8.1) | 30.9 (7.0) | 29.9 (5.9) | 33.0 (8.3) | 31.2 (7.1) |
| Current tobacco use, *n (%)* | 141 (31.7) | 75 (23.7) | 216 (28.3) | 127 (36.0) | 68 (27.3) | 195 (29.0) |
| Prescribed metformin, *n (%)* | 268 (60.2) | 157 (49.5) | 425 (55.8) | 246 (65.8) | 138 (53.3) | 384 (57.1) |
| Clozapine-associated ADR, *n (%)* |  |  |  |  |  |  |
| Weight gain | 308 (69.2) | 253 (79.8) | 561 (73.6) | 276 (69.0) | 218 (80.1) | 494 (73.5) |
| Type 2 diabetes | 88 (19.8) | 72 (22.7) | 160 (21.0) | 77 (19.2) | 62 (22.8) | 139 (20.7) |
| Clozapine dose, *n (%)* |  |  |  |  |  |  |
| 25 –174 mg | 56 (12.6) | 54 (17.0) | 110 (14.4) | 51 (12.8) | 45 (16.5) | 96 (14.3) |
| 175 – 600 mg | 328 (73.7) | 226 (71.3) | 554 (72.7) | 297 (74.2) | 194 (71.3) | 491 (73.1) |
| 601 – 900 mg | 26 (5.8) | 9 (2.8) | 35 (4.6) | 22 (5.5) | 9 (3.3) | 31 (4.6) |
| ≤ 24 or >900 mg | 3 (0.7) | 0 (0.0) | 3 (0.4) | 1 (0.1) | 0 (0.0) | 1 (0.1) |
| Chose not to answer | 32 (7.2) | 28 (8.8) | 60 (7.9) | 29 (7.2) | 24 (8.8) | 53 (7.9) |
| Clozapine dose in mg, Mean *(SD)* | 345.2 (163.4) | 304.9 (154.2) | 328.5 (160.8) | 345.5 (163.4) | 309.7 (159.3) | 331.2 (162.6) |
| Clozapine treatment duration, *n (%)* |  |  |  |  |  |  |
| ≤ 3months | 8 (1.8) | 7 (2.2) | 15 (1.5) | 8 (2.0) | 6 (2.2) | 14 (2.1) |
| 4-6 months | 3 (0.7) | 6 (1.9) | 9 (1.2) | 3 (0.8) | 5 (1.8) | 8 (1.2) |
| 7-12 months | 11 (2.5) | 7 (2.2) | 18 (2.4) | 11 (2.8) | 7 (2.6) | 18 (2.7) |
| > 12 months | 411 (92.4) | 293 (92.1) | 704 (92.4) | 368 (92.0) | 249 (91.5) | 617 (91.8) |
| Chose not to answer | 12 (2.6) | 5 (1.6) | 17 (2.2) | 10 (2.5) | 5 (1.8) | 15 (2.2) |

Since participant recruitment was based on clozapine dispensing history, nearly all participants (99.1%) reported having ever been prescribed clozapine in the past 4.5 years. The majority (92.4%) had received clozapine treatment for at least one year (Table 1), and 92.7% were taking clozapine at the time of the survey.

Current tobacco use was reported by 28.3% of participants, whereas cannabis (2.9%) and methamphetamine use (0.9%) were uncommon. The mean (SD) daily clozapine dose was 328.5 (160.8) mg (range 25–850 mg), with 72.7% reporting 175–600 mg. Among the 35 participants reporting a high dose (601–900 mg),13 were current smokers, reaffirming that tobacco smoking is an inducer of clozapine metabolism^30–33^.

Clozapine dose information was missing for 60 participants (7.9%), and three individuals reported potentially erroneous doses (<25 mg or >900 mg) (see Table 1). In addition, data on metformin use, BMI, and smoking status was missing for 50 (6.6%), 72 (9.4%), and 82 (10.8%) participants, respectively. Older age (OR=1.03, *p*=0.001) and clozapine-associated weight gain (OR=0.62, *p*=0.012) were associated with missingness.

Overall, 73.6% of all participants reported clozapine-associated weight gain and 21.0% reported T2D. The cohort was predominantly composed of individuals of European ancestry (88.2%), with smaller proportions of East Asian (4.2%), South Asian (5.2%), and other ancestries. Considering the modest sample size of non-European ancestry participants, subsequent analyses were restricted to European ancestry participants.

### The effect of genetic liability for T2D on clozapine-associated T2D remains significant after accounting for clozapine treatment

To evaluate the predictive value of PRS*_T2D_* on self-reported clozapine-associated T2D (hereafter referred to as ADR*_T2D_*), we first fitted a baseline regression model including age, sex, BMI, and 4 PCs (Supplementary Table 1). We then extended the baseline model by including self-reported current tobacco use, clozapine dose, and whether they had been prescribed metformin while taking medication to treat symptoms of SCZ (hereafter referred to as smoking, clozapine, and metformin, respectively).

In the extended model, metformin showed a strong inverse association (OR= 0.08, 95% CI 0.04– 0.14, *p*=1.01E-16) whereas smoking (OR=1.92, 95% CI 1.10–3.36, *p*=2.16E-02) was positively associated with higher odds of ADR*_T2D_*, and BMI no longer significantly predicted ADR*_T2D_* (Supplementary Table 1).

When PRS*_T2D_* was added to the extended model, PRS*_T2D_* explained an additional 2.1% of variance in ADR*_T2D_* (Δ Nagelkerke’s R^2^=0.021) with each one standard deviation increase in PRS*_T2D_* resulting in a 1.69-fold increase in odds of ADR*_T2D_* (OR= 1.69, 95% CI 1.20–2.42, *p*=3.33E-03). Notably, the addition of the PRS attenuated the magnitude of effects of age, sex, metformin, and clozapine, whereas the effect of smoking increased (Figure 1, Supplementary Table 1).

**Figure 1:**
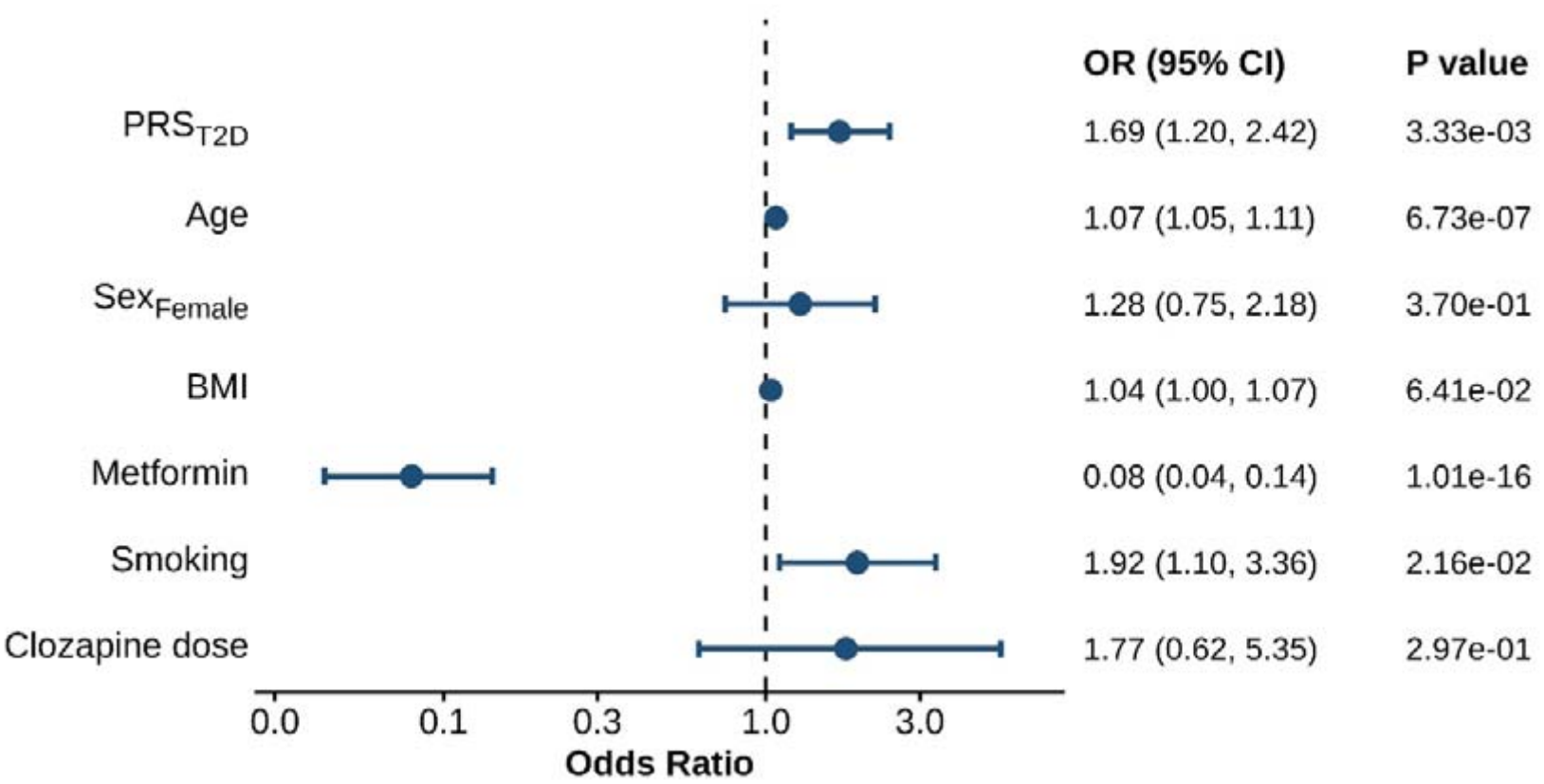
Forest plot showing the association between type 2 diabetes (T2D) and the polygenic risk score for T2D (PRS_T2D_). The x-axis represents the odds ratios and 95% confidence intervals (95% CI). The y-axis represents the independent predictors of T2D.

### No evidence of effect modification of PRS*_T2D_* by metformin use and smoking

We next tested whether differences in smoking status or metformin use modified the effects of genetic liability for T2D on ADR*_T2D_*. Although the interaction effects were not statistically significant, including them in the model increased the magnitude of the main effect of PRS on ADR*_T2D_*. Additionally, the direction of effects remained consistent suggesting that the effect of genetic liability was broadly consistent across the exposure subgroups (Figure 2, Supplementary Table 1). In this model, each one standard deviation increase in PRS*_T2D_* was associated with a twofold increase in the odds of ADR*_T2D_* (OR =2.05, 95% CI 1.28–3.39, *p*=3.81E-03).

**Figure 2:**
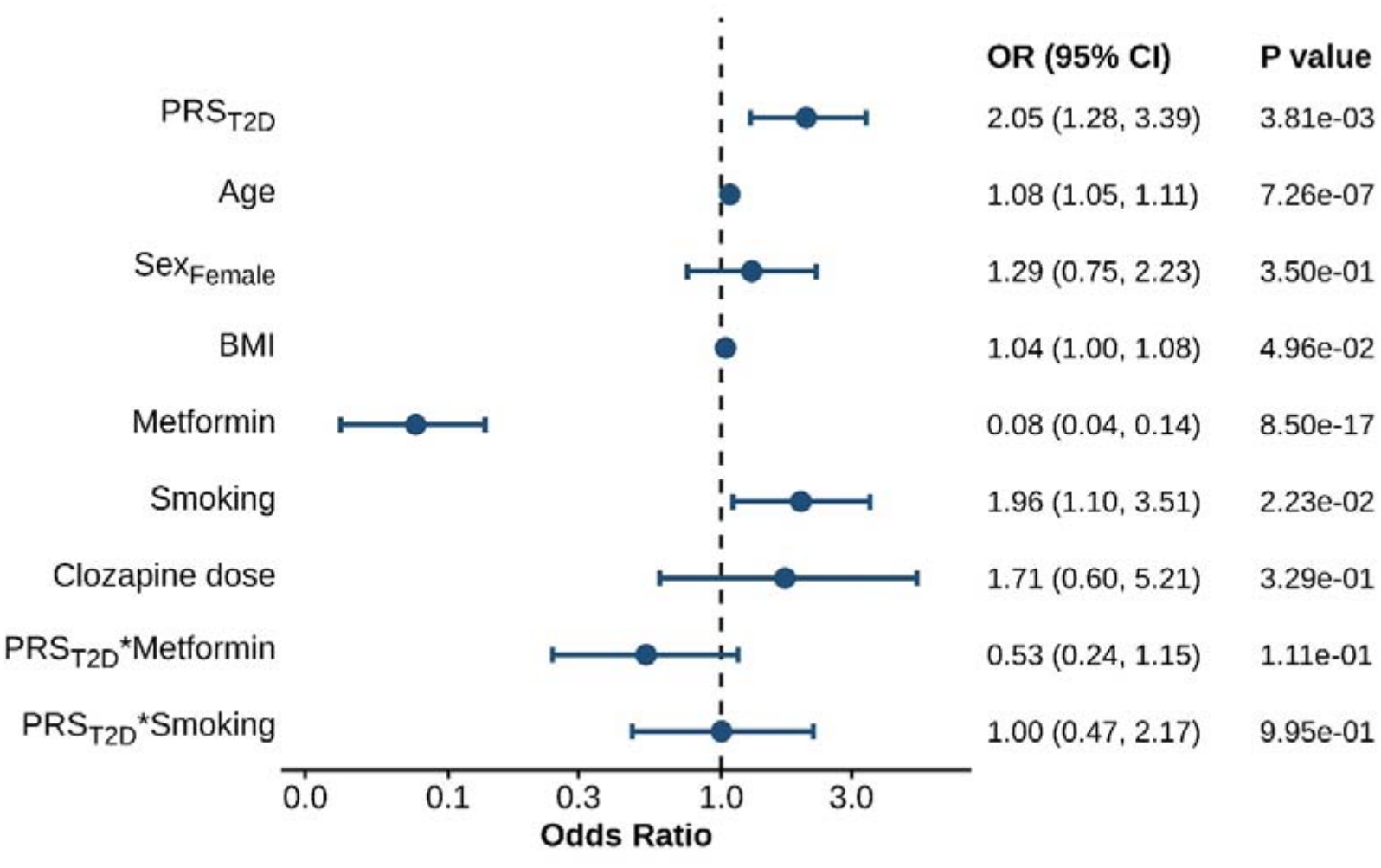
Forest plot showing the association between type 2 diabetes (T2D) and the polygenic risk score for T2D (PRS_T2D_) after adjusting for two PRS_T2D_ interaction effects. The x-axis represents the odds ratios and 95% confidence intervals (95% CI). The y-axis represents independent predictors of T2D.

### Sensitivity analysis

To assess the robustness of the model to the effects of missingness, we imputed the missing covariate data and performed a sensitivity analysis using data from all 672 participants (see Methods). The results from the sensitivity analysis were highly consistent with those obtained from the complete-case analyses except for sex where the direction of effect was reversed but nonetheless remained statistically non-significant (Supplementary Table 1). Across 20 iterations of imputed data, PRS*_T2D_* explained an additional 1.3% in the mean variance in ADR*_T2D_* which is 0.8% lower than that observed in the complete-cases analysis. In the extended model, the interaction between PRS and metformin was statistically significant (OR=0.45, 95% CI 0.23–.87, *p*=1.78E-02) suggesting that metformin use attenuated the genetic liability for T2D in this cohort.

### PRS*_T2D_* identified individuals at elevated risk of developing T2D who may benefit from genetic screening for type 2 diabetes prior to clozapine treatment

Having established the case for genetic liability, we then investigated whether risk differed significantly across the PRS*_T2D_* distribution (Supplementary Figure S2). We compared the risk of ADR*_T2D_* between individuals in the lowest quintile (reference group) to those in other quintiles of the PRS*_T2D_* distribution (Supplementary Table 2). After adjusting for clinical, genetic, and demographic covariates, individuals in the top 20% had 2.5 times higher odds of reporting ADR*_T2D_* compared the reference group (OR=2.53, 95% CI 1.14–5.79, *p*=2.44E-02). Given the relatively high prevalence of metabolic syndrome and T2D among individuals with SCZ irrespective of their antipsychotic treatment, incorporating PRS into their baseline clinical assessments may facilitate early identification of individuals at increased risk. These individuals are most likely to derive the greatest benefit from closer metabolic monitoring and preventive interventions.

### The effect of genetic liability for BMI on self-reported BMI persists after adjusting for clozapine treatment

We next tested whether genetic liability for higher BMI (PRS*_BMI_*) was associated with higher self-reported BMI. We first fitted a baseline model with age, sex, and 4 PCs before adding metformin, clozapine, and PRS*_BMI_* (Supplementary Table 3). After adjusting for clinical and demographic covariates, inclusion of PRS*_BMI_* explained in an additional 3.2% (ΔR^2^ =0.032) of the variance in BMI. In the full model, a one standard deviation change in PRS*_BMI_* was associated with a 1.36 kg/m^2^ increase in BMI (β=1.36, 95% CI 0.75–1.97, *p*= 1.54E-06). Notably, metformin was associated with a 3.81 kg/m^2^ reduction in BMI (β=-3.85, 95% CI −5.02–2.59, *p*=1.64E-09) whereas being female was associated with a 2.45 kg/m^2^ increase in BMI (β=2.45, 95% CI 1.23–3.66, *p*=8.66E-05).

We also fitted a model including interaction effects between PRS*_BMI_* and smoking, as well as PRS*_BMI_* and metformin (Supplementary Table 3). No significant interaction effects were detected, indicating that the association between PRS*_BMI_* and BMI was consistent across exposure subgroups. Nevertheless, inclusion of these terms increased the magnitude of the effect of PRS*_BMI_* (β =1.72, 95% CI 0.67–2.77, *p*=1.43E-03).

The results from multiple imputation were consistent with complete case analysis in both magnitude and direction except PRS*_BMI_* where the effect was attenuated and was no longer statistically significant as well as the effect of the interaction between PRS*_BMI_* and metformin ( β=1.40, 95% CI (-.05–2.85, *p*=5.84E-02) where the direction of effect was reversed.

### Genetic liability for BMI is not associated with an elevated risk for clozapine-associated T2D

Given the well documented relationship between higher BMI and increased risk for T2D^34^, we examined whether the PRS*_BMI_* was associated with ADR*_T2D_*. After adjusting for clinical and demographic covariates PRS*_BMI_* showed no evidence of association with ADR*_T2D_*(OR=0.97, 95% CI 0.75–1.26, *p*=0.83), indicating that genetic predisposition to higher BMI did not contribute to ADR_T2D_ in this sample (Supplementary Table 4).

### The impact of clozapine is more important than the effect of BMI genetic liability on weight gain

We next examined whether PRS*_BMI_* was associated with clozapine-associated weight gain (hereafter ADR*_WeightGain_*). The distribution of ADR*_WeightGain_* cases and controls across standardized PRS is provided in Supplementary Figure S3. In the full model, PRS*_BMI_* did not appreciably increase the variance in ADR*_WeightGain_* (Δ Nagelkerke’s R^2^=0.001). However, being female (OR=1.64, 95% CI 1.04–2.63, *p*=3.52E-02) was associated with higher odds, and metformin (OR=0.35, 95% CI 0.21– 0.58, *p*=4.72E-05) was associated lower odds of ADR*_WeightGain_* (Supplementary Table 5).

As a corollary analysis, we included BMI as an additional covariate in the model and assessed whether individuals who had a higher BMI were more likely to report weight gain. In the full model, PRS*_BMI_* was not associated with weight gain (OR=0.97, 95% CI 0.77–1.22, *p*=0.78) but higher BMI was associated with 1.14 times higher odds of ADR*_WeightGain_* (OR=1.14, 95% CI 1.09– 1.19, *p*=1.15E-08) (Supplementary Table 5) suggesting that patients with higher BMI were more likely to report weight gain.

### No evidence for effect modification by BMI polygenic risk score

Finally, we assessed whether interaction between PRS*_BMI_* and metformin as well as between PRS*_BMI_* and smoking were associated with variable effects on weight gain. After adjusting for age, sex, metformin, clozapine, smoking, and 4 PCs, we found no evidence that the association between PRS*_BMI_* and weight gain varied according to smoking status or metformin use (Supplementary Table 5). Neither the interaction between PRS*_BMI_* and metformin exposure (OR=0.83, 95% CI 0.50–1.39, *p*=0.48) nor that between PRS *_BMI_* and smoking status (OR=1.23, 95% CI 0.78–1.97, *p*=0.37) was statistically significant.

## Discussion

We found that the PRS for T2D in the general population is a strong independent predictor of T2D and can improve T2D risk estimation in clozapine-treated patients. We also demonstrated that metformin use is associated with significantly lower risk of both weight gain and T2D, but that clozapine dose is not associated with either outcome in this cohort.

Although clozapine has been implicated in adverse metabolic outcomes^6,7,35^, it remains the most effective drug for TRS^36,37^. Our finding that the risk of T2D in patients treated with clozapine is not independent of genetic susceptibility for T2D is consistent with the hypothesis that clozapine exposure exacerbates underlying pathological liability. In vitro studies by Contreras-Shannon, et al. ^12^ have revealed that clozapine induces mitochondrial dysfunction in insulin responsive cells leading to metabolic syndrome and T2D. Therefore, it is likely that chronic exposure to clozapine may push an individual’s inherited risk above the threshold required to manifest clinical symptoms.

Our finding that individuals in the top quintile of the PRS*_T2D_* distribution had 2.5 times higher odds of developing ADR*_T2D_* represents an opportunity for improving patient outcomes through risk stratification and precision prescribing. By incorporating PRS in screening algorithms, clinicians would have an opportunity to identify patients at the greatest risk of T2D prior to treatment initiation, allowing optimal treatment allocation and monitoring.

On the other hand, the absence of significant association between PRS*_BMI_* and weight gain in this study is in contrast with findings from a recent multi-ancestry study in the general population in which PRS_BMI_ explains 7.2-17.5% of the variance in weight gain across ancestry groups^29^. These results suggest that the genetic architecture of clozapine-associated weight gain might be different from that indexed by PRS*_BMI_* in the general population. However, the results presented here are based on perceived rather than empirically measured changes in weight, which may account for this difference in findings.

The absence of a strong association between clozapine dose with either ADR*_T2D_*, ADR*_WeightGain_* or BMI suggests that rather than a linear dose-effect relationship, a threshold dose or other increasing dose effect may be involved. Previous studies have reported significant interindividual variation in clozapine pharmacokinetics leading to variable drug exposure for patients prescribed the same dose^38,39^. de Leon, et al. ^40^ reported that total plasma clozapine (clozapine and norclozapine) rather than the clozapine dose explained dose related adverse outcomes of clozapine. However, using data from 4,495 participants of European ancestry, Shepherd, et al. ^27^ recently reported that plasma clozapine but not norclozapine levels were associated with T2D. Conversely, Rask, et al. ^41^ reported that neither clozapine nor norclozapine were associated with either BMI, weight gain or metabolic syndrome in a sample of 190 participants. Considering these conflicting findings, future studies should explore this relationship in larger and more genetically diverse samples. The strong inverse association between metformin use and both T2D and ADR*_WeightGain_* is consistent with metformin’s therapeutic profile and provides an additional layer of evidence in support of the current recommendation on the co-commencement of metformin with clozapine^13^.

The results of this study should be interpreted within the following limitations. Firstly, the phenotypes for T2D and weight gain we used in the analysis were based on self-report measures and may be affected by recall or reporting biases. Notably, in Australia there are no centralised diagnostic registries which could be used to confirm a diagnosis of T2D. Moreover, for the patients prophylactically prescribed metformin, diagnostic confirmation would necessitate drastic interventions such as withdrawal of metformin (up to 120 days) to reliably measure glycaemic control based on glycated haemoglobin (HbA1c). Considering the demonstrable clinical benefit of metformin in antipsychotic treated patients^15^ such an approach is neither practical nor ethical. Secondly, due to the cross-sectional design of the study, we could not independently verify whether the reported metabolic outcomes were secondary to treatment exposure or not. This uncertainty is further compounded by residual confounding from unmeasured clinical and or lifestyle factors as well as missing data. However, under the assumption of missingness-at-random, the odds ratios estimated from our complete case analysis are likely to be unbiased^42^.

In summary, PRS for T2D are strong independent predictors of T2D and incorporating them in baseline clinical assessment alongside prophylactic metformin treatment holds significant potential for simultaneously reducing the burden of metabolic ADRs while expanding clozapine treatment uptake. Future prospective studies should explore the feasibility and cost effectiveness of incorporating genetic screening in baseline psychiatric assessment.

## Materials and Methods

### The ClozaGene study

The ClozaGene Study cohort has been described in detail elsewhere^43^. In brief, the study enrolled 1,021 adults across Australia who had filled at least one prescription for clozapine within the previous 4.5 years. Consistent with the Treatment Response and Resistance in Psychosis (TRRIP) definition^44^, clozapine is prescribed for patients with TRS, and prescription history is frequently utilized as a proxy for TRS status in research studies. Participants self-reported sociodemographic and clinical information, including psychiatric diagnoses, clozapine dose and duration of exposure, concomitant medication use, tobacco and cannabis consumption, measures of therapeutic response, ADRs, and overall health and wellbeing. Genetic data is available for 762 (74.6%) of these participants.

Clozapine-associated ADR phenotypes for T2D and weight gain were derived from positive responses to “Diabetes (Type 2)” and “Weight gain” options from the prompt “Please indicate if you have ever experienced any of the following while taking Clozapine”. Body mass index (kg/m^2^) was computed from self-reported weight (kg) and height (m).

All aspects of the project were approved by the QIMR Berghofer Human Research Ethics Committee (P3556). In addition, the study mail-out was also approved by the *Services Australia* External Request Evaluation Committee (EREC reference number RMS2532). The Helsinki Declaration, as well as applicable institutional and governmental regulations concerning the ethical use of human volunteers were followed during all the phases of this research.

### Genotyping, imputation and quality control

Genotyping was performed using the Illumina Global Screening Array v3.0 (GSAv3). Standard quality control (QC) was performed to remove variants with GenTrain score<0.6, SNP call rate < 0.95, minor allele frequency <0.01, and Hardy-Weinberg equilibrium (HWE) deviation (*p*< 10^-6^) before imputation was conducted using Minimac4^45^ and the 1000 Genomes (1KG) Phase 3 v5 reference panel^46^ on the Michigan Imputation Server^47^. Variants with an imputation quality score (R^2^) ≥ 0.6 were considered well imputed and retained for polygenic risk score calculation in this study. Principal Components were calculated using the Michigan Imputation server which uses LASER to project individual data into a PCA reference space constructed from samples from the Human Genome Diversity Project^48^.

### Polygenic risk score construction

Polygenic risk scores (PRS) were calculated using GWAS summary statistics for BMI and T2D from recent large-scale studies in individuals of European ancestry. The T2D GWAS summary statistics generated by the Type 2 Diabetes Global Genetics Initiative (T2DGI) including 242,283 cases and 1,569,734 controls were downloaded from the DIAGRAM website (https://diagram-consortium.org/downloads.html). BMI summary statistics from the GIANT-UK Biobank European ancestry meta-analysis (N=681,275) were downloaded from the GIANT consortium (https://giant-consortium.web.broadinstitute.org/GIANT_consortium_data_files).

Standard QC to exclude ambiguous (A/T or G/C), duplicate or multiallelic SNPs, low-quality SNPs (INFO < 0.8, where available) or MAF <0.01 was applied to the summary statistics prior to PRS construction. Alleles were converted to COJO format following standard harmonisation procedures. Posterior SNP effect estimates were derived using SBayesRC, a Bayesian framework that leverages population specific linkage disequilibrium (LD) structure and functional genomic annotations to improve estimation of joint SNP effects from GWAS summary statistics^49^. Analyses were performed in GCTB (v2.5.4) using the UK Biobank (ukbEUR_Imputed) LD reference panel together with the functional annotations (Baseline LD v2.2) provided with SBayesRC^49^.

Individual PRS values for T2D (PRS*_T2D_*) and BMI (PRS*_BMI_*) were then calculated as the dosage-weighted sum of effect alleles across all high quality variants available in the ClozaGene genotype data using PLINK v2.000a6 LM^50^. The resulting raw PRS were standardised (mean=0, SD=1) and included in multivariable regression models. The subsequent analyses were restricted to European ancestry participants.

### Missing data assessment

Patterns of data missingness were examined by generating binary indicators of whether participants had missing values in any of the analysis variables. The association between missingness and observed participant characteristics were assessed using logistic regression with missingness status modelled as a function of age, sex, and ADR*_T2D_* or ADR*_WeightGain_* as status predictors. The variables associated with missingness were incorporated into all subsequent analyses under a missing-at-random assumption.

### Association between PRS and self-reported T2D, BMI, and weight gain

Associations between PRS*_BMI_* and BMI, PRS*_T2D_* and ADR*_T2D_*, PRS*_BMI_* and ADR*_WeightGain_*, and PRS*_BMI_* and ADR*_T2D_* were examined using nested multivariable regression models. All baseline regression models included age (at the time of completing the questionnaire), sex (male as reference), and first 4 PCs. To evaluate the incremental contribution of clinical covariates, we extended the baseline model through the sequential inclusion of additional self-reported measures i.e. clozapine dose, current tobacco use (cigarettes, vaping, or other tobacco products), and whether participants had been prescribed metformin while taking medication to treat symptoms of SCZ. Tobacco smoking is a well-documented non-genetic predictor of clozapine pharmacokinetics. Cigarette smoking releases polycyclic aromatic hydrocarbons that induce CYP1A2, the principal clozapine metabolizing enzyme. Consequently, patients who smoke generally require higher clozapine doses to achieve effective target therapeutic concentration (350-600ng/ml)^31,33,51^. Metformin has demonstrated superior efficacy in preventing or attenuating clozapine-associated weight gain and it is often co-prescribed for patients initiating antipsychotic treatment^13,15^.

To assess the independent contribution of the PRS, we compared the full model with the extended baseline models including clinical covariates. The incremental variance (R²) explained by addition of the PRS to the model is reported as the variance attributable to genetic risk. We report odds ratios (OR) and 95% confidence intervals (95% CI) for binary outcomes and beta (β) with 95% CI for continuous outcomes.

### Assessment of effect modification by modifiable risk factors

To evaluate whether the association between PRS and the self-reported ADRs varied according to smoking status or metformin use, we included separate interaction terms for PRS and smoking status as well as PRS and metformin use within the multivariable regression models. Models were adjusted for the same covariates included in the primary analyses.

### Sensitivity analysis

As a sensitivity analysis, missing covariate data were imputed using multiple imputation by chained equations implemented in the R package mice (v 3.19.0) ^52^. Regression estimates were pooled across imputed data sets using Rubin’s rules and compared with complete case only results to assess the robustness of the findings to missing data.

## Acknowledgments

We thank all the participants for giving their time to contribute to this study.

## Author contributions

A.B.M, P.A.L, and S.E.M conceptualized the study. S.E.M acquired funding. J.M.A, R.K.P, A.B.M, P.A.L, and S.E.M curated the data. Data analysis and interpretation were conducted by A.B.M and supervised by P.A.L, S.E.M. A.B.M prepared the original draft manuscript. All authors reviewed and edited the manuscript. The corresponding authors attest that all listed authors meet authorship criteria and that no others meeting the criteria have been omitted.

## Data availability

The GWAS summary statistics used in this study are publicly available from their respective consortium websites. ClozaGene Study data are not publicly available due to ethical, privacy and consent restrictions. Collaboration may be considered subject to appropriate ethical approvals.

## Code availability

All analyses were performed using open-source software tools. SBayesRC (https://github.com/zhilizheng/SBayesRC) was used to estimate SNP effect sizes used in PRS construction. Raw individual-level PRS were calculated using PLINK v2.00a6 LM (https://www.cog-genomics.org/plink/2.0/). Statistical analyses and visualisations were performed in R (v4.5.0) (https://www.r-project.org/).

## References

1. Zhao, C. et al. Genetic susceptibility of cardiometabolic outcomes in schizophrenia spectrum disorders. Schizophrenia Research 292, 103–115 (2026).

2. Firth, J. et al. The Lancet Psychiatry Commission: a blueprint for protecting physical health in people with mental illness. Lancet Psychiatry 6, 675–712 (2019).

3. Burschinski, A. et al. Metabolic side effects in persons with schizophrenia during mid- to long-term treatment with antipsychotics: a network meta-analysis of randomized controlled trials. World Psychiatry 22, 116–128 (2023).

4. Chang, D., See, Y.M., Yee, J.Y., Law, C. & Lee, J. Obesity Associated With Symptomatic Remission in Clozapine-Treated Individuals With Treatment-Resistant Schizophrenia. J Clin Psychopharmacol (2025).

5. Pillinger, T. et al. Comparative effects of 18 antipsychotics on metabolic function in patients with schizophrenia, predictors of metabolic dysregulation, and association with psychopathology: a systematic review and network meta-analysis. Lancet Psychiatry 7, 64–77 (2020).

6. Lau, S.L. et al. Predicting Weight Gain in Patients Treated With Clozapine: The Role of Sex, Body Mass Index, and Smoking. Journal of Clinical Psychopharmacology 36, 120–124 (2016).

7. Wong, K.C.-Y. et al. Long-term metabolic side effects of second-generation antipsychotics in Chinese patients with schizophrenia: A within-subject approach with modelling of dosage effects. Asian Journal of Psychiatry 100, 104172 (2024).

8. Weston-Green, K., Huang, X.-F. & Deng, C. Second Generation Antipsychotic-Induced Type 2 Diabetes: A Role for the Muscarinic M3 Receptor. CNS Drugs 27, 1069–1080 (2013).

9. Mayfield, K. et al. Glucagon-like peptide-1 agonists combating clozapine-associated obesity and diabetes. Journal of Psychopharmacology 30, 227–236 (2016).

10. Li, L. et al. Functional coupling between MC4R and Kir7.1 contributes to clozapine-induced weight gain in female mice. Nature Communications 17, 9139 (2026).

11. He, M., Deng, C. & Huang, X.-F. The Role of Hypothalamic H1 Receptor Antagonism in Antipsychotic-Induced Weight Gain. CNS Drugs 27, 423–434 (2013).

12. Contreras-Shannon, V. et al. Clozapine-induced mitochondria alterations and inflammation in brain and insulin-responsive cells. PLoS One 8, e59012 (2013).

13. Carolan, A. et al. Metformin for the Prevention of Antipsychotic-Induced Weight Gain: Guideline Development and Consensus Validation. Schizophrenia Bulletin 51, 1193–1205 (2025).

14. Sobral, M.V.S. et al. Effects of glucagon-like peptide-1 receptor agonists on metabolic outcomes in antipsychotic-treated patients with schizophrenia: A systematic review and meta-analysis. Schizophrenia Research 297, 8–16 (2026).

15. Yu, O. et al. Metformin co-commencement at time of antipsychotic initiation for attenuation of weight gain: a systematic review and meta-analysis. Ther Adv Psychopharmacol 14, 20451253241255476 (2024).

16. Siskind, D. et al. Absolute neutrophil count and adverse drug reaction monitoring during clozapine treatment: consensus guidelines from a global Delphi panel. Lancet Psychiatry 13, 77–86 (2026).

17. Polcwiartek, C., Jensen, S.E., Frøkjær, J.B. & Nielsen, R.E. Prevalence of cardiovascular risk factors and disease in patients with schizophrenia: baseline results from a prospective cohort study with long-term clinical follow-up. Schizophrenia 11, 95 (2025).

18. Rødevand, L. et al. Characterizing the Shared Genetic Underpinnings of Schizophrenia and Cardiovascular Disease Risk Factors. American Journal of Psychiatry 180, 815–826 (2023).

19. Kopal, J. et al. Mapping genetic convergence across brain structure, mental health, and cardiometabolic disease. Communications Medicine 6, 416 (2026).

20. Shepherd, R. et al. Disentangling the relationship between psychiatric disorders, cardiometabolic abnormalities, and antipsychotics: A systematic review of genomic studies. Schizophrenia Research 291, 119–134 (2026).

21. Mohanty, P. et al. Metabolic Dysfunction in Psychiatric Disorders: A Narrative Review of Shared Pathways Between Mental Illness and Cardiometabolic Disease. Cureus 18, e111469 (2026).

22. Arruda, A.L. et al. Genomic insights into the comorbidity between type 2 diabetes and schizophrenia. Schizophrenia 10, 22 (2024).

23. Niu, B. et al. Genome-Wide Association Analyses Identify Distinct Genetic Architectures for Extreme Early-Onset and Late-Onset T2D. Diabetes Obes Metab 28, 11132–11142 (2026).

24. Yengo, L. et al. Meta-analysis of genome-wide association studies for height and body mass index in ~700000 individuals of European ancestry. Human Molecular Genetics 27, 3641–3649 (2018).

25. Suzuki, K. et al. Genetic drivers of heterogeneity in type 2 diabetes pathophysiology. Nature 627, 347–357 (2024).

26. Corfitsen, H.T., Krantz, B., Larsen, A. & Drago, A. Molecular pathway analysis associates alterations in obesity-related genes and antipsychotic-induced weight gain. Acta Neuropsychiatrica 32, 72–83 (2020).

27. Shepherd, R. et al. Genetic epidemiological pipeline identifies candidate markers of clozapine-induced metabolic dysfunction: implications for precision prescribing. The World Journal of Biological Psychiatry 27, 787–806 (2026).

28. Wray, N.R. et al. From Basic Science to Clinical Application of Polygenic Risk Scores: A Primer. JAMA Psychiatry 78, 101–109 (2021).

29. Smit, R.A.J. et al. Polygenic prediction of body mass index and obesity through the life course and across ancestries. Nature Medicine 31, 3151–3168 (2025).

30. Tanzer, T. et al. Smoking, plasma concentration, antipsychotic polypharmacy and adverse drug reaction burden in clozapine outpatients. Australian & New Zealand Journal of Psychiatry 0, 00048674251412103 (2026).

31. Lenk, H.Ç. et al. Impact of NFIB and CYP1A variants on clozapine serum concentration— A retrospective naturalistic cohort study on 526 patients with known smoking habits. Clinical and Translational Science 16, 62–72 (2023).

32. Flanagan, R.J. et al. Adverse Reactions to Clozapine: Plasma Clozapine in Relation to Smoking Status. J Clin Psychopharmacol 46, 36–43 (2026).

33. Flanagan, R.J., Hunter, S., Obee, S.J. & Reeves, S. Clozapine: Dose, Sex, Ethnicity, Smoking Habit, Age, Body Weight, and Plasma Clozapine and N-Desmethylclozapine (Norclozapine) Concentrations in Clinical Practice. Journal of clinical psychopharmacology 43, 131–138 (2023).

34. Jayedi, A., Aune, D. & Shab-Bidar, S. High body mass index within the normal weight range and risk of type 2 diabetes and hypertension in US and Europe: a systematic review and meta-analysis. International Journal of Obesity (2026).

35. Mendoza, M. & Lindenmayer, J.P. N-Desmethylclozapine: Is There Evidence for its Antipsychotic Potential? Clinical Neuropharmacology 32, 154–157 (2009).

36. Siskind, D., McCartney, L., Goldschlager, R. & Kisely, S. Clozapine v. first- and second-generation antipsychotics in treatment-refractory schizophrenia: systematic review and meta-analysis. The British Journal of Psychiatry 209, 385–392 (2016).

37. Siskind, D., Siskind, V. & Kisely, S. Clozapine Response Rates among People with Treatment-Resistant Schizophrenia: Data from a Systematic Review and Meta-Analysis. The Canadian Journal of Psychiatry 62, 772–777 (2017).

38. Pardiñas, A.F. et al. Pharmacokinetics and pharmacogenomics of clozapine in an ancestrally diverse sample: a longitudinal analysis and genome-wide association study using UK clinical monitoring data. Lancet Psychiatry 10, 209–219 (2023).

39. Lock, S.K. et al. Mediation and longitudinal analysis to interpret the association between clozapine pharmacokinetics, pharmacogenomics, and absolute neutrophil count. Schizophrenia 9, 74 (2023).

40. de Leon, J., Schoretsanitis, G., Kane, J.M. & Ruan, C.-J. Using therapeutic drug monitoring to personalize clozapine dosing in Asians. Asia-Pacific Psychiatry 12, e12384 (2020).

41. Rask, S.M. et al. Clozapine:norclozapine ratio as a marker of metabolic risk and therapeutic response and effect of valproate on clozapine levels. British Journal of Clinical Pharmacology n/a (2026).

42. Bartlett, J.W., Harel, O. & Carpenter, J.R. Asymptotically Unbiased Estimation of Exposure Odds Ratios in Complete Records Logistic Regression. American Journal of Epidemiology 182, 730–736 (2015).

43. Lind, P.A., Parker, R.K., Northwood, K., Siskind, D.J. & Medland, S.E. Clozapine Efficacy and Adverse Drug Reactions Among a Nationwide Study of 1021 Australians Prescribed Clozapine: The ClozaGene Study. Schizophr Bull 51, 458–469 (2025).

44. Howes, O.D. et al. Treatment-Resistant Schizophrenia: Treatment Response and Resistance in Psychosis (TRRIP) Working Group Consensus Guidelines on Diagnosis and Terminology. Am J Psychiatry 174, 216–229 (2017).

45. Fuchsberger, C., Abecasis, G.R. & Hinds, D.A. minimac2: faster genotype imputation. Bioinformatics 31, 782–784 (2015).

46. Auton, A. et al. A global reference for human genetic variation. Nature 526, 68–74 (2015).

47. Das, S. et al. Next-generation genotype imputation service and methods. Nature Genetics 48, 1284–1287 (2016).

48. Forer, L. et al. Imputation Server PGS: an automated approach to calculate polygenic risk scores on imputation servers. Nucleic Acids Research 52, W70–W77 (2024).

49. Zheng, Z. et al. Leveraging functional genomic annotations and genome coverage to improve polygenic prediction of complex traits within and between ancestries. Nature Genetics 56, 767–777 (2024).

50. Chang, C.C. et al. Second-generation PLINK: rising to the challenge of larger and richer datasets. GigaScience 4 (2015).

51. Smith, R.L. et al. Identification of a novel polymorphism associated with reduced clozapine concentration in schizophrenia patients-a genome-wide association study adjusting for smoking habits. Transl Psychiatry 10, 198 (2020).

52. van Buuren, S. & Groothuis-Oudshoorn, K. mice: Multivariate Imputation by Chained Equations in R. Journal of Statistical Software 45, 1–67 (2011).

