## Supplementary Figures for "Divergent effects of genetic risk for type 2 diabetes and BMI among individuals taking clozapine for treatment refractory schizophrenia"

**^#^**Equal last author

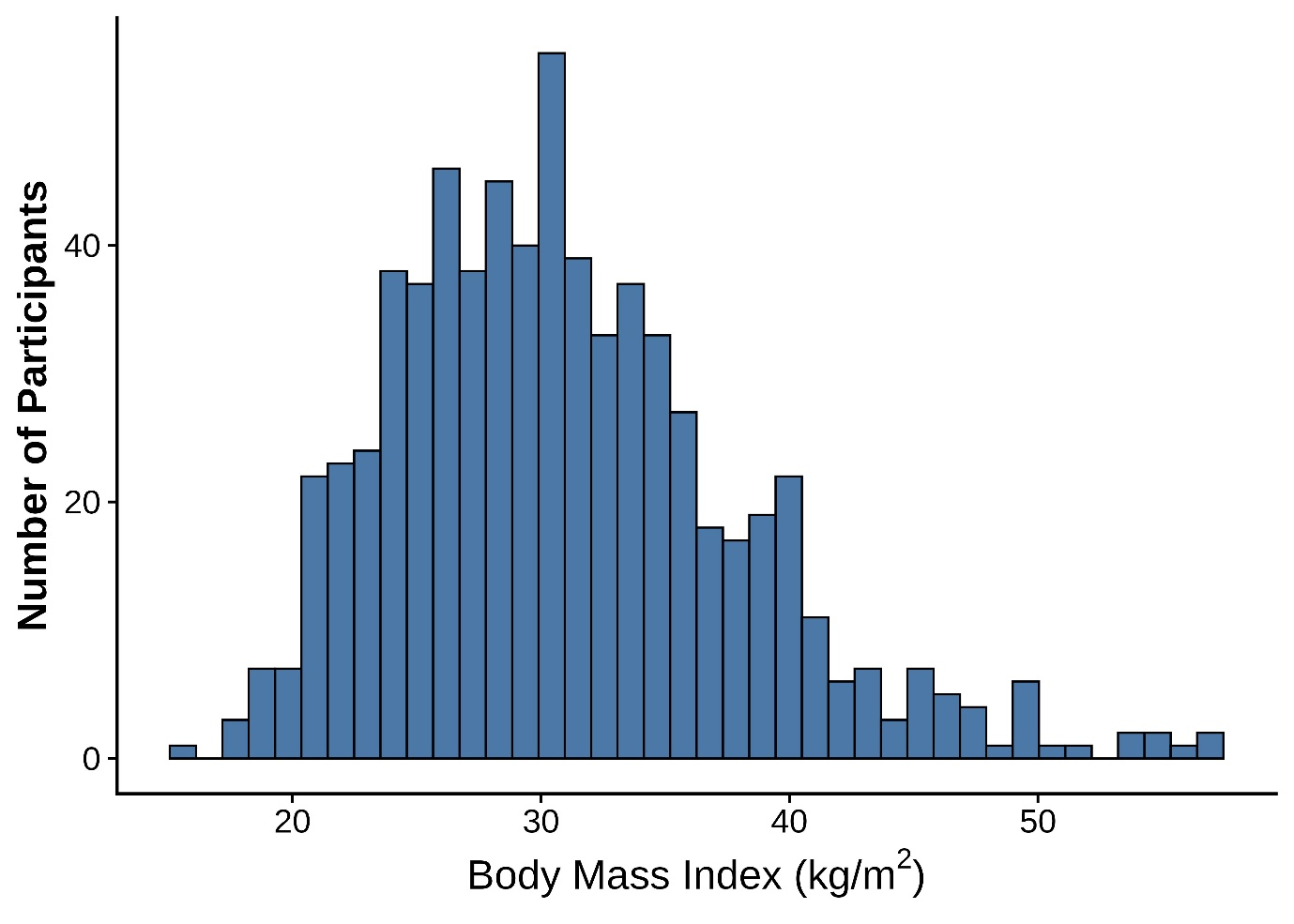

**Supplementary Figure S1**. Distribution of self-reported body mass index (BMI) at the time of the ClozaGene survey.

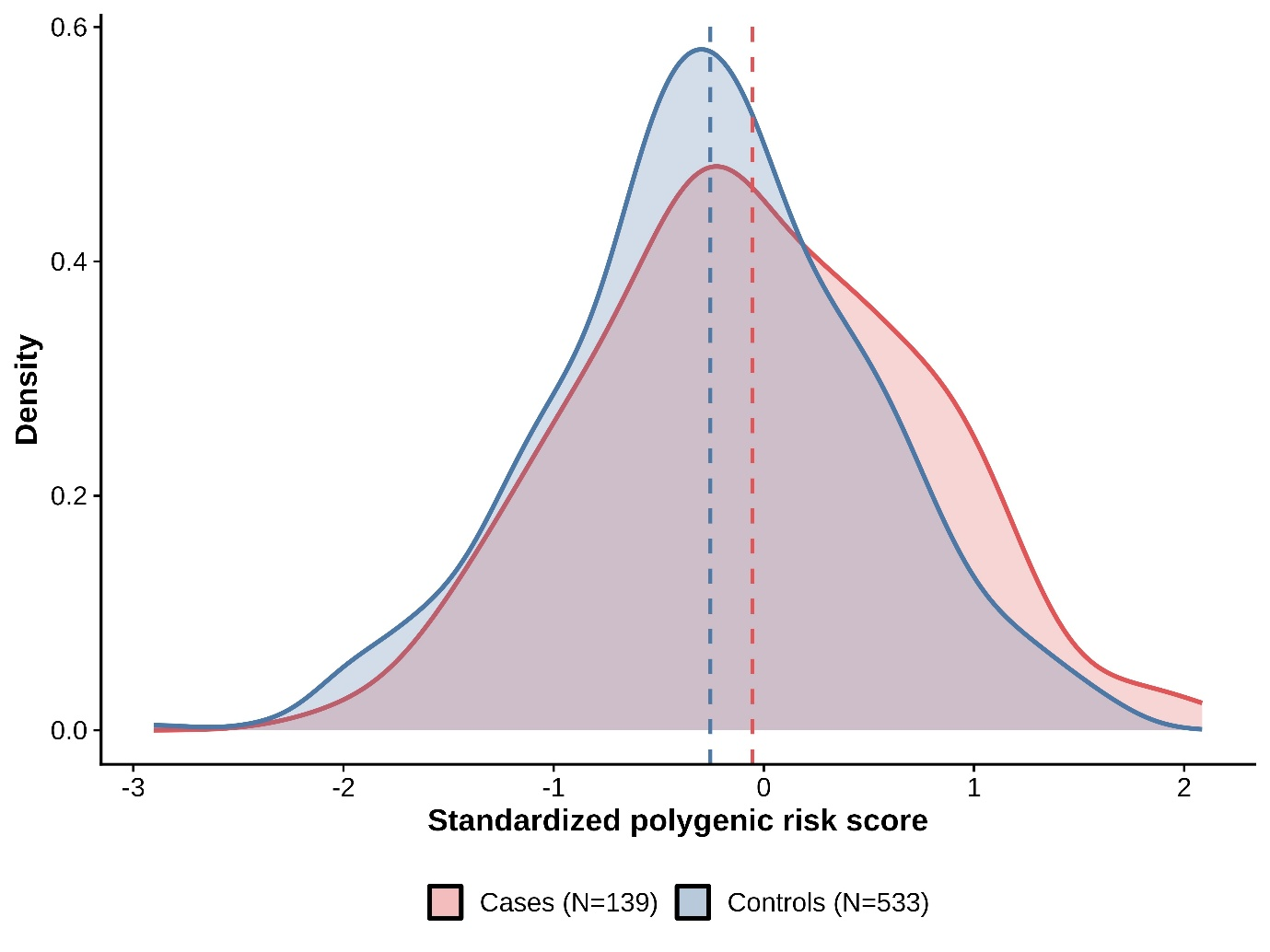

**Supplementary Figure S2**: Distribution of the standardised type 2 diabetes polygenic risk score (PRS_T2D_) among clozapine associated type 2 diabetes (ADR_T2D_) cases and controls in the ClozaGene cohort. The x-axis shows standardized PRS_T2D_. The red and blue vertical dashed lines represent the mean PRS_T2D_ in the cases and controls, respectively.

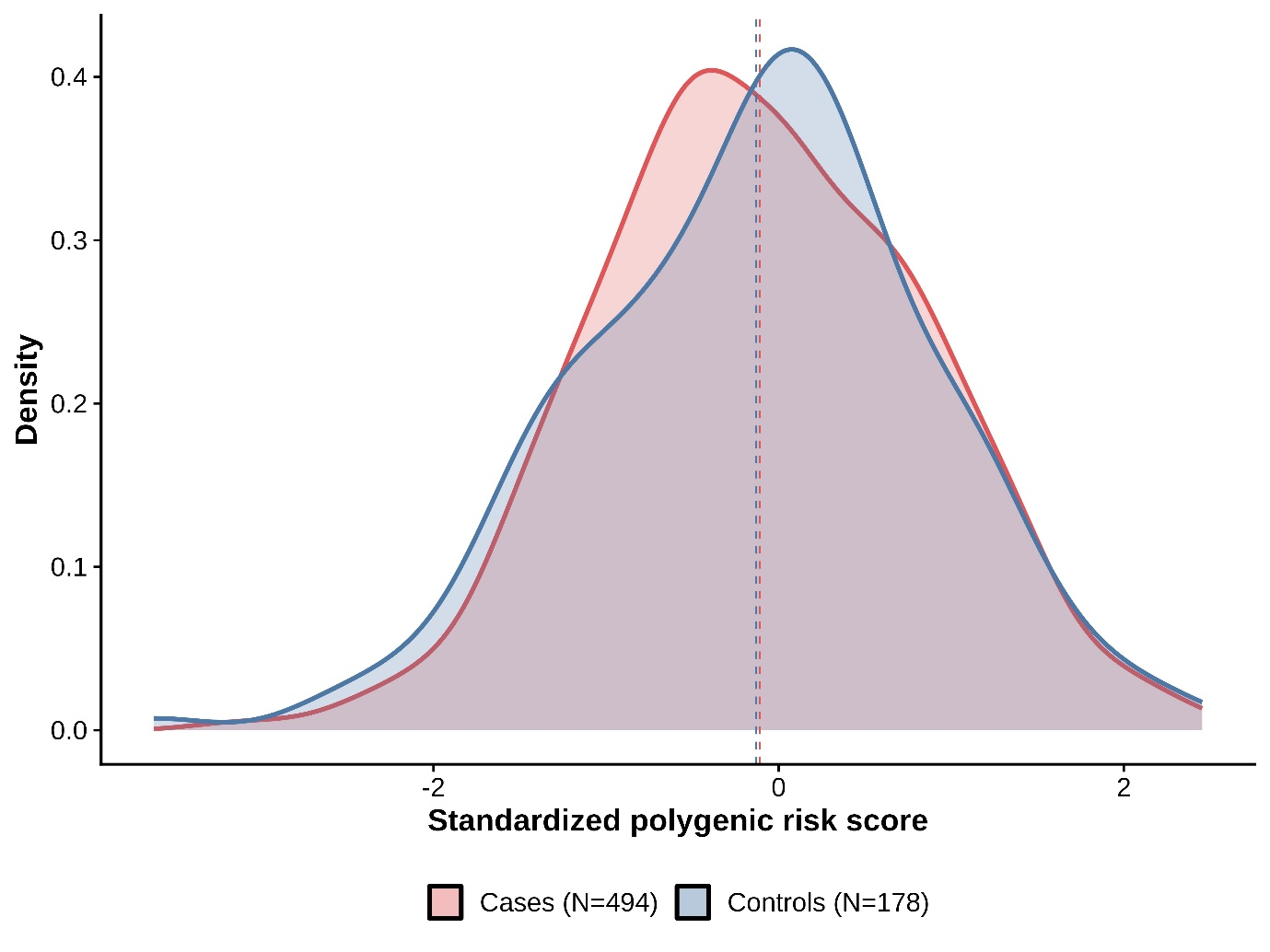

**Supplementary Figure S3**: Distribution of the standardised body mass index polygenic risk score (PRS_BMI_) among clozapine associated weight gain (ADR_WeightGain_) cases and controls in the ClozaGene cohort. The x-axis shows standardized PRS_BMI_. The dashed vertical lines show the mean PRS_BMI_ in cases and controls.
